# Respiratory variation in the T8-referenced cardiothoracic ratio on supine anteroposterior chest radiographs: Quantification, component decomposition, and correction in healthy volunteers

**DOI:** 10.64898/2026.12.22.26371245

**Authors:** Tatsuyoshi Ikenoue, Takayuki Myose, Ryohei Fujisaki, Takehiro Matsui, Tomoko Tateyama, Minako Azuma

## Abstract

The cardiothoracic ratio (CTR) on supine anteroposterior (AP) chest radiographs varies with respiratory phase, which must be considered in serial within-patient comparisons. We quantified respiratory variation and its components in healthy individuals and developed and validated a correction predicting expiratory CTR from inspiratory CTR. The thoracic diameter was measured at a level targeted to the upper margin of T8 (T8-referenced CTR). The correction form (adding changes in mm) was selected using paired inspiratory–expiratory computed tomography (CT) scans of 10 patients from a public dataset. Ninety healthy volunteers underwent supine AP radiography at maximal inspiration and quiet expiration, with two observers measuring independently. Volunteers were randomized into derivation (n = 30) and validation (n = 60) groups. Following this form, derivation-group mean changes in cardiac and thoracic diameters were added to validation-group inspiratory values to predict expiratory CTR (component-wise correction). The primary outcome, D, was the reduction in absolute prediction error after correction. The analysis plan was registered before data aggregation. In the validation group, the absolute between-phase CTR difference averaged 5.306 percentage points (95th percentile, 9.71). After correction, the mean absolute predicted–measured difference fell to 3.289 points (mean per-participant reduction D, 2.017; 95% confidence interval, 1.382–2.652). Between-phase disagreement at a CTR of 0.50 fell from 24 participants before correction to 10 after correcting expiratory values to the inspiratory phase. Among the methods compared, linear regression yielded the smallest prediction error. Post hoc, excluding one participant with a measurement protocol deviation, the mean absolute difference fell from 4.395 to 2.407 points (n = 59). Among the remaining 89 participants, mean contributions to increased expiratory CTR were 2.26 points from cardiac widening and 1.71 from thoracic narrowing (ratio 0.76). Both changes contributed to respiratory variation in the T8-referenced CTR; correction using their mean changes reduced expiratory prediction error in internal validation.

## Introduction

The cardiothoracic ratio (CTR) is the transverse cardiac diameter divided by the internal thoracic diameter on a frontal chest radiograph. Since its description in 1919, it has been used as a simple index of the size of the cardiac silhouette [1,2]. CTR is also related to prognosis. In outpatients with chronic heart failure, a CTR above 0.50 was associated with increased mortality and hospitalization [3]. In patients with chronic kidney disease, the trajectory of the CTR over time was associated with the risk of end-stage kidney disease and death [4]. Thus, the CTR is assessed on single images and measured repeatedly for within-patient comparisons. In patients who cannot stand, chest radiographs are obtained using portable equipment in the supine anteroposterior (AP) projection. In emergency departments and intensive care units, AP radiographs outnumber posteroanterior (PA) radiographs [5], and in intensive care units, chest radiography is the most frequently performed imaging examination [6,7]. Supine AP CTR has also been used to assess fluid status and monitor patients receiving mechanical ventilation [8,9]. Serial image comparisons require distinguishing changes in CTR attributable to the patient’s condition from those attributable to imaging conditions.

Among the imaging conditions, the effect of projection is well known. In 165 candidates for kidney transplantation who underwent both upright PA and supine AP radiography, the CTR was 0.47 on upright PA images and 0.51 on supine AP images [10]. The anteriorly located heart is more magnified on AP images and the source-to-image distance is shorter [5]. This projection magnification can be calculated geometrically, and methods have been reported for converting the supine AP transverse cardiac diameter to its PA equivalent using the source-to-image distance [5,11]. The CTR also changes with the respiratory phase. The original description of CTR already noted that the heart appears long and narrow at the extreme of inspiration and broad at the extreme of expiration. The thoracic diameter also changes with the respiratory phase, and exposure at mid-inspiration was recommended [1]. In 43 patients who underwent inspiratory and expiratory CT, the CTR on CT was 44.3% at inspiration and 48.8% at expiration [12]. On supine AP radiographs of 22 patients before open-heart surgery (CTR data were available for 21 patients), the mean CTR was 0.51 at inspiration and 0.59 at expiration [13]. In serial supine AP radiographs of patients receiving mechanical ventilation, the SD of the change in CTR was 0.04–0.08; however, the respiratory phase at exposure was not reported [9]. Few reports have quantified the magnitude and components of respiratory variation in supine AP CTR in healthy individuals.

Understanding the components of respiratory variation requires recognizing that the CTR is a ratio. With the transverse cardiac diameter H and the internal thoracic diameter T, CTR = H/T, and its change can be expressed using a first-order approximation:

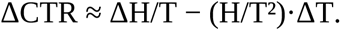

The first term represents the contribution of the change in cardiac diameter, whereas the second term represents that of the change in thoracic diameter. Because the second term is multiplied by H/T, that is, by the CTR itself, a change in thoracic diameter has a larger effect at higher CTR values. On expiration, the diaphragm rises cranially, and the heart moves mainly in the craniocaudal direction, a motion that is linearly related to diaphragmatic movement [14,15]. The heart changes both position and shape [16], and in the supine position, the ribs rotate and the thoracic diameter changes [17]. The position of the heart changes with both posture and respiration [18]. Based on these findings, cardiac widening and thoracic narrowing are expected to occur together on expiration, with both contributing to an increase in CTR. Widening of the cardiac diameter on expiration was noted in the original description [1] and in a CT report [12]. However, on radiographs, these anatomical changes are superimposed on projection magnification. CT, which allows both true three-dimensional size and projected values to be calculated for the same individual, offers a means of exploring this relationship.

This study had three aims. The first was to use inspiratory and expiratory CT to explore respiratory changes in the transverse cardiac and internal thoracic diameters, examine their relationship with projection, and determine the form of the correction. The second was to quantify the difference in CTR between maximal inspiration and quiet expiration on supine AP chest radiographs of healthy individuals and decompose this difference into the contributions of changes in cardiac and thoracic diameters. The third was to apply the correction to a separate group of individuals and examine whether the difference in CTR between the two phases decreased.

## Methods

### 1. Study design and overview

The study was conducted in two stages (Fig 1). In the first stage, publicly available CT data (inspiratory and expiratory scans of 10 patients) were used to examine respiratory changes in the transverse cardiac and internal thoracic diameters, both in terms of true size and in projection, and to determine the form of the correction. This exploratory stage examined the relationship between respiratory changes and projection and informed the selection of the form of the correction. In the second stage, 90 healthy volunteers underwent supine AP radiography at maximal inspiration and quiet expiration. The 90 participants were randomly allocated to a derivation group of 30 and a validation group of 60. The mean changes in the transverse cardiac and internal thoracic diameters estimated in the derivation group were used as the corrections and applied to the validation group to evaluate the prediction of expiratory CTR.

**Fig 1.**
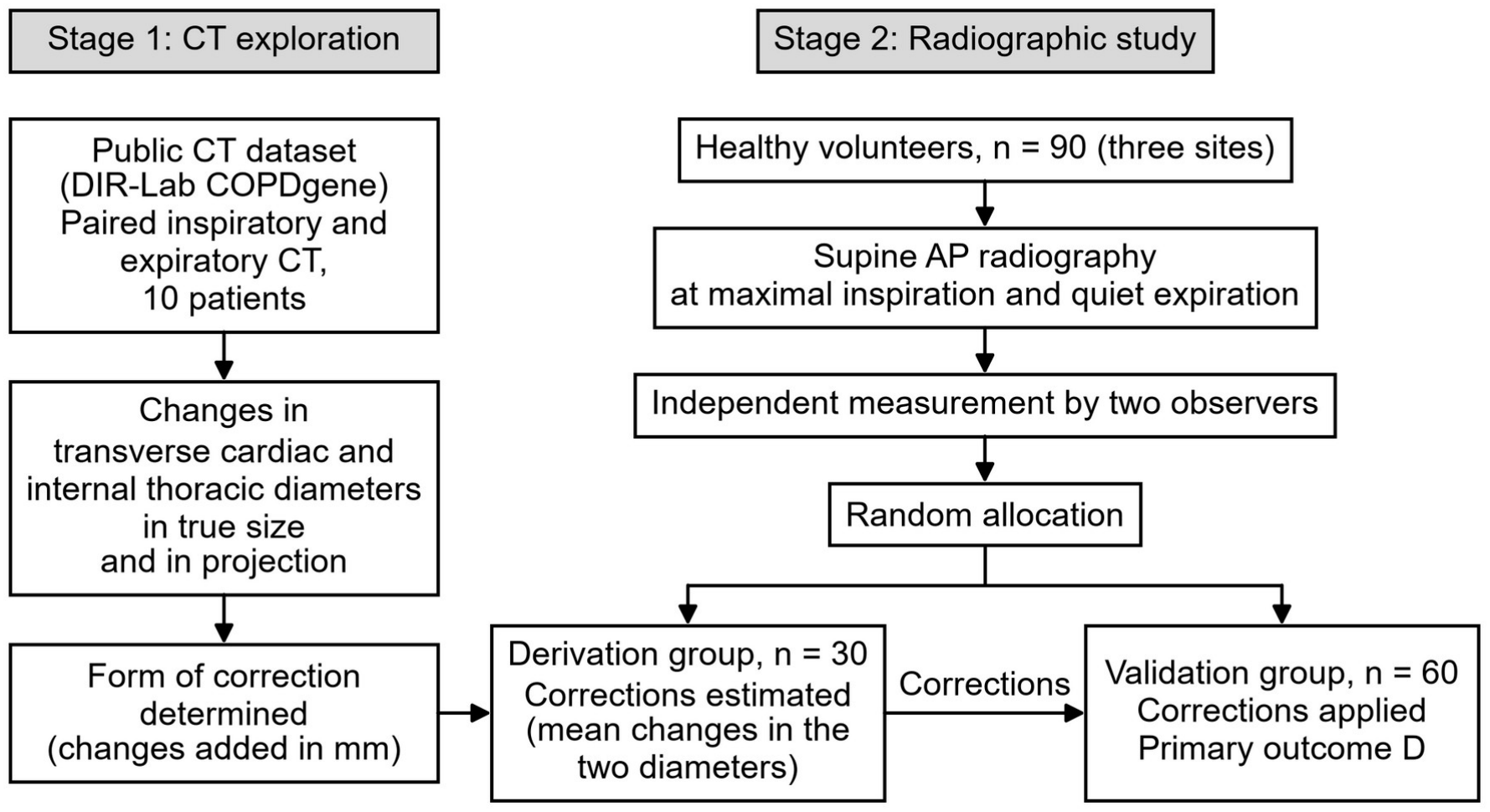
Study flow. In the first stage, respiratory changes in the transverse cardiac and internal thoracic diameters were examined in terms of true size and in projection using publicly available CT data (paired inspiratory and expiratory scans of 10 patients), and the form of the correction was determined. In the second stage, 90 healthy volunteers underwent supine AP radiography at maximal inspiration and quiet expiration, and two observers independently measured the images. The 90 participants were randomly allocated to a derivation group of 30 and a validation group of 60, and the corrections estimated in the derivation group were applied to the validation group.

### 2. CT exploration and selection of the form of the correction

We used 10 pairs of inspiratory and expiratory CT scans from the COPDgene set of DIR-Lab, a publicly available CT dataset [19]. All 10 pairs were obtained from patients with COPD and acquired in the supine position during breath-holds at maximal-effort inspiration and quiet expiration [19]. The slice thickness was 2.5 mm.

The heart, left and right ribs, vertebrae, and trachea were automatically segmented using TotalSegmentator [20]. The version used at the time of segmentation and the model resolution setting were not recorded (the version in the current analysis environment is 2.17.0). For the heart, the mask of the heart class (heart) was used. The transverse cardiac diameter was defined as the maximum left–right width of the heart mask. Because this mask included the right pulmonary artery, it was truncated at a plane 20 mm caudal to the tracheal bifurcation to exclude the pulmonary arteries. The portion caudal to this plane was considered the heart, and the search for the maximum width excluded the region within 10 mm caudal to the cut plane. The internal thoracic diameter was measured within a band extending ±20 mm craniocaudally from the centroid of the T8 vertebral body (17 slices). In each slice, the distance between the inner margins of the left and right rib masks was measured row by row, and the 95th percentile was calculated. These values were then averaged across slices. Among T6, T7, and T8, T8 was selected as the reference vertebra because the SD of the internal thoracic diameter within the band was smallest at T8 for the mean, maximum, and standard error (the magnitude of the respiratory change was not a criterion). These lengths represented the true three-dimensional sizes without projection magnification. The widths were obtained as the distance between the edges of the mask rather than between the voxel centers. The CT CTR was obtained by dividing the transverse cardiac diameter by the internal thoracic diameter.

Using the same CT scans, we calculated the values transferred to the image plane in the supine AP geometry (projected values). The image plane was placed 20 mm dorsal to the most posterior point on the back, and the source was placed 1000 mm above the center of the image plane. The magnification of a structure was defined as M = SID ÷ (distance from the source to the structure), and the X-ray beam was approximated as monochromatic. The projected transverse cardiac diameter was obtained by projecting the heart mask onto the image plane in this geometry and measuring the width of its outline. The projected internal thoracic diameter was not measured directly on the projected image but was obtained by multiplying the three-dimensional internal thoracic diameter by the magnification at the depth of the inner rib margins. Because structures overlap in the anteroposterior direction in projection and the posterior ends of the ribs are projected medially, the methods tested for measuring the inner margins on the projected image (three methods were evaluated) were unsuccessful. With magnification M defined as the projected value ÷ the true-size value, the change in a projected value, ΔP, was decomposed as follows:

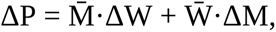

where W represents the true-size value and the bar denotes the mean of inspiration and expiration. M for the internal thoracic diameter is the magnification at the depth of the inner rib margins, and M for the transverse cardiac diameter is an effective value obtained by dividing the width of the projected outline by the true-size width. No projection calculations were performed for upright PA geometry.

An index of diaphragmatic displacement, d (change in the mean height of the lung base), was obtained as follows. In each phase, the height of the most caudal voxel was determined at each left–right and anteroposterior position of the lungs (defined as the union of the five lobes). These heights were averaged over all positions where lung tissue was present, and the height of the centroid of the reference vertebra was subtracted. The value of d was defined as expiration − inspiration. This d does not represent the height of the diaphragmatic dome and differs from the d measured on radiographs in this study (Methods 4). The slope of a line fitted through the origin to the change in internal thoracic diameter plotted against d was defined as the ratio k. The internal thoracic diameters used to calculate k were measured using the same definition with a separate program, and the resulting values agreed with those in Table 1 to within 0.1 mm.

**Table 1.** Transverse cardiac diameter, internal thoracic diameter, and CTR in the 10 CT patients (lengths in mm, CTR in points)

| Quantity | True 3D size: inspiration | True 3D size: expiration | Projected: inspiration | Projected: expiration |
|---|---|---|---|---|
| Transverse cardiac diameter, mean (SD) | 113.31 (16.47) | 126.22 (11.91) | 146.60 (20.77) | 159.72 (17.17) |
| Internal thoracic diameter, mean (SD) | 247.34 (20.64) | 242.20 (22.99) | 297.24 (27.86) | 287.79 (32.26) |
| CTR, mean (SD) | 45.86 (5.86) | 52.20 (3.07) | 49.43 (6.25) | 55.60 (3.28) |
| Expiratory − inspiratory CTR difference, median (mean) | 6.26 (6.33) |  | 6.01 (6.17) |  |

To determine the form of the correction, we compared the forms for predicting expiratory values from inspiratory values in the 10 patients: multiplication by a ratio (multiplicative; the ratio estimated as the ratio of means or by least squares), addition of a difference (additive), prediction of the expiratory value by a linear function of the inspiratory value (linear regression), application of the mean expiratory value to all patients without using their inspiratory values, and separate application of the changes in the transverse cardiac and internal thoracic diameters (component-wise correction; changes applied in mm or as proportions). This comparison was performed using 12 combinations of predicted quantity (CTR, transverse cardiac diameter, and internal thoracic diameter), type of value (projected, three-dimensional true size), and method of evaluation (fit to the 10 patients, leave-one-out validation). The forms were compared using the root mean square (RMS) of the leave-one-out residuals because the degrees of freedom of the fitted residuals differed between the forms. For the projected CTR, we tested whether the slope of the linear regression differed from 1 (corresponding to the additive form), 1.135 (corresponding to the multiplicative form), or 0 (corresponding to a constant) using a t-test for the regression slope (two-sided, 8 degrees of freedom).

On the basis of this comparison, the radiographic analysis used the form in which changes were added in mm, with component-wise correction as the primary correction method (Methods 5). Component-wise correction was selected as the primary method because it allowed changes in the transverse cardiac and internal thoracic diameters to be examined separately. The linear regression form, which had the smallest prediction error on CT, was also included as a correction method.

### 3. Participants and imaging

The participants were healthy volunteers recruited from the staff of the three sites through notices posted within the hospitals and internal e-mails. The inclusion criteria were age 20 years or older, written informed consent from the individual, and the ability to remain supine and follow breathing instructions. The exclusion criteria were pregnancy or possible pregnancy, a history of respiratory or cardiac disease, and a history of thoracic or diaphragmatic surgery. In this study, “healthy” refers to individuals to whom none of these exclusion criteria applied. No upper age limit was set. Participants were recruited from September 5, 2026, to September 14, 2026. Imaging was performed from September 14, 2026, to October 6, 2026. In total, 90 participants were imaged at three sites (33, 23, and 34), and none were excluded based on the eligibility criteria.

Imaging was performed solely for this study. Using a fixed X-ray unit, each participant was placed in a horizontally supine position on the examination table (Bucky table), and two AP radiographs were taken in succession, the first at maximal inspiration and the second at quiet expiration. This order was used because, when the radiation field is set at maximal inspiration, the lungs at quiet expiration remain within the field. The participants’ arms were placed at their sides. Breathing instructions were given by reading aloud a card with standardized wording in Japanese. For the expiratory exposure, participants were not instructed to breathe out but were asked to hold their breath with the words “OK, hold it there.” At all three sites, imaging was performed by the same individual. Before participant imaging began, the procedure was tested on one individual who was not a study participant. Images of this individual were not included in the analysis. The imaging geometry was the same at all three sites: a source-to-image distance (SID) of 1057 mm and a distance of 57 mm from the tabletop surface to the detector plane. Imaging used computed radiography (CR), with a pixel size of 0.175 mm. An anti-scatter grid was used. The anteroposterior chest diameter (the height of the highest point of the chest in the supine position, approximately at the level of the xiphoid process) was measured with a tape measure during quiet breathing and recorded in whole centimeters.

### 4. Image measurement and the T8-referenced CTR

Two radiological technologists (observers A and B) measured all 180 images independently of each other. Neither observer participated in the imaging procedures. Measurements were made using dedicated measurement software, and the images were presented in random order. Both observers used the same order, and the two images of the same participant were measured consecutively. The observers were blinded to each participant’s group, site, and allocation. However, they knew which two images belonged to the same participant and knew the respiratory phase, because the procedure required comparing the two images to align them at the same vertebral level and the imaging order was fixed (inspiration, then expiration).

The following points and lines were placed on each image (Fig 2). Left and right refer to the participant’s left and right sides, respectively.

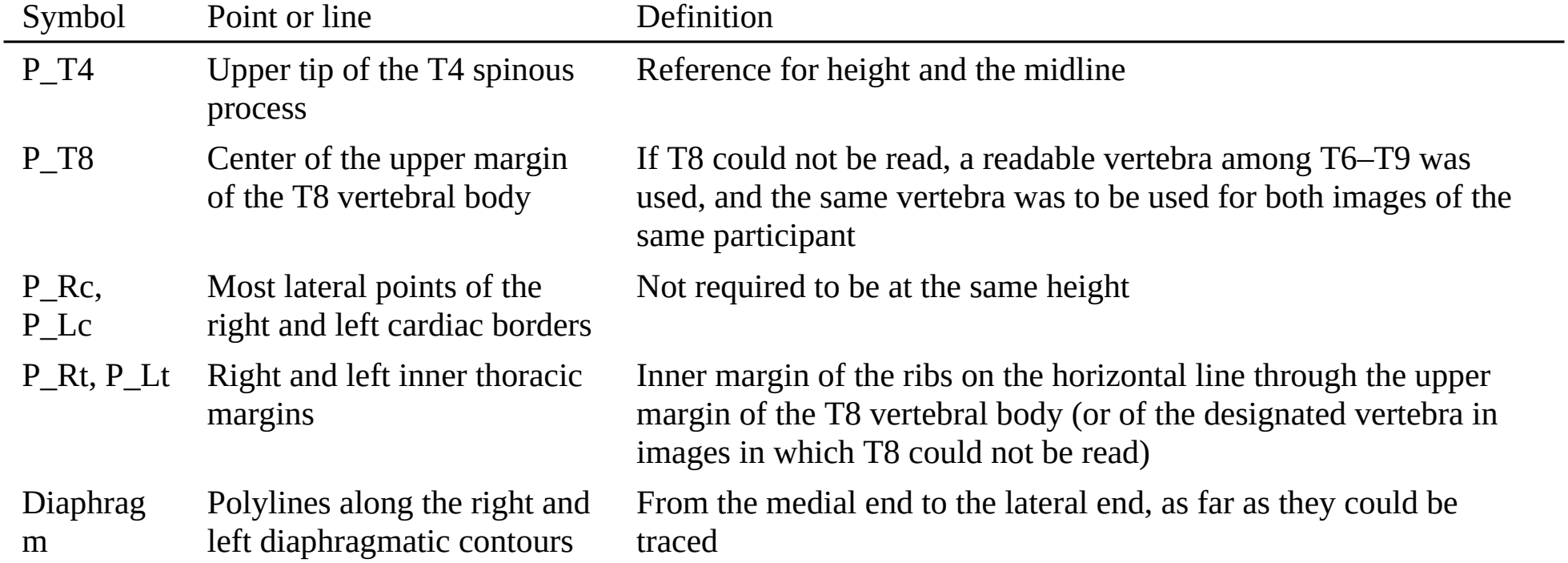

**Fig 2.**
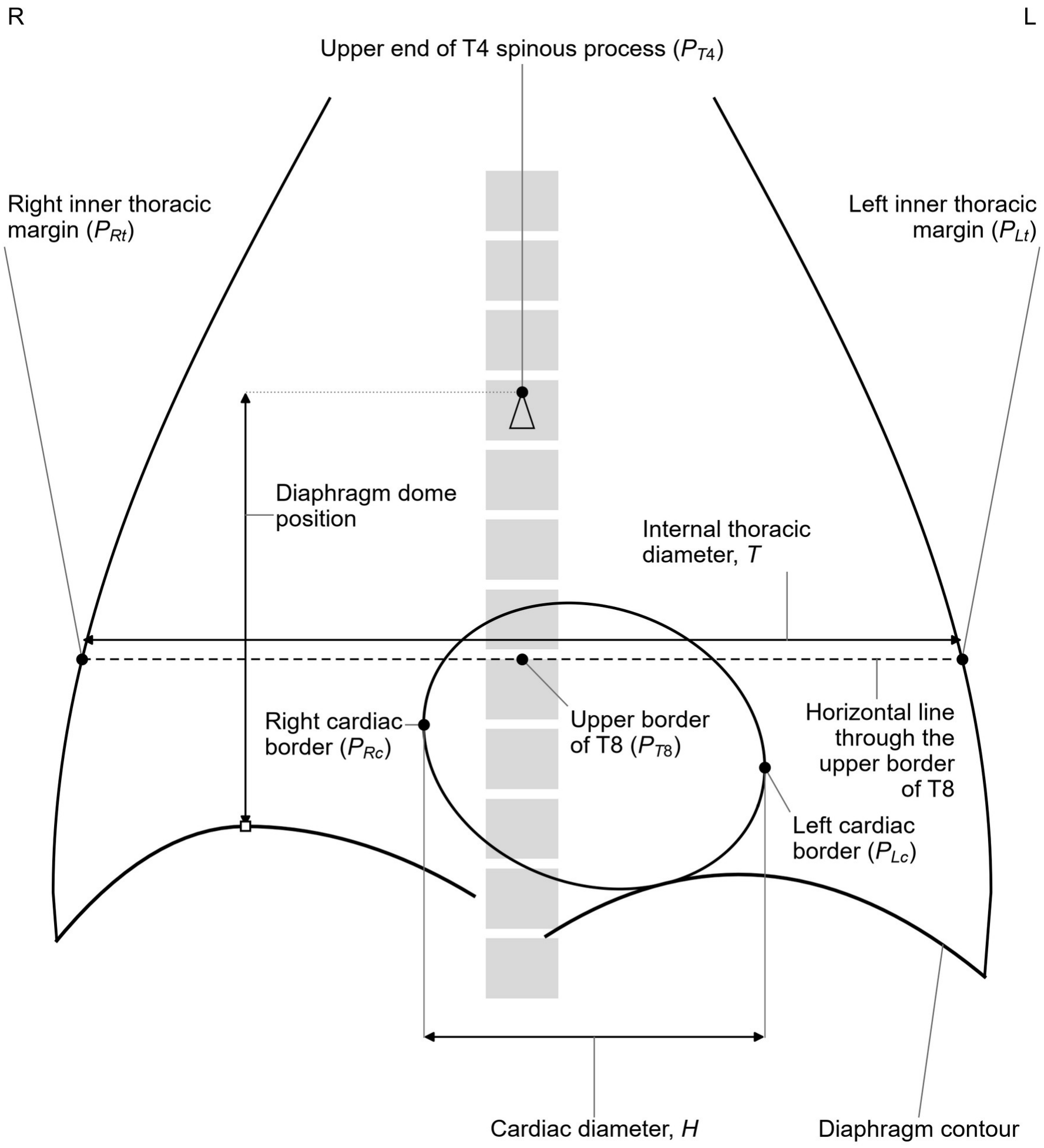
Schematic of the measured points and lines. The line drawing is modeled on a supine AP chest radiograph; it is schematic and not drawn to scale. Left and right refer to the participant’s left and right sides; the participant’s right is shown on the left of the figure. The transverse cardiac diameter H is the horizontal distance between P_Rc and P_Lc, and the internal thoracic diameter T is the distance between P_Rt and P_Lt on the horizontal line (dashed) through the upper margin of the T8 vertebral body. The arrow for T is drawn slightly above the dashed line to avoid overlap. The position of the diaphragmatic dome is the vertical distance between the most cranial point of the diaphragm line and P_T4; only the right side is shown in the figure. d is the difference between expiration and inspiration in the mean of the right and left dome positions.

The procedure manual specified that the inner thoracic margins be placed on the inner margin of the ribs on the horizontal line through the upper margin of the T8 vertebral body (or the designated vertebra in images in which T8 could not be read). The heights at which these points were actually placed are shown in Results 2. Points at which a structure could not be identified were recorded as “unreadable” rather than estimated. With x as the horizontal and y as the vertical image coordinate (smaller toward the head), the following quantities were obtained:

- Transverse cardiac diameter H = x(P_Lc) − x(P_Rc)
- Internal thoracic diameter T = x(P_Lt) − x(P_Rt)
- CTR = H/T
- Position of the diaphragmatic dome: the vertical distance between the most cranial point of the diaphragm polyline and P_T4 (on each side).
- Diaphragmatic displacement d: the difference between expiration and inspiration in the mean of the right and left dome positions (expiration − inspiration). A negative value indicated that the diaphragm rose cranially during expiration.

The lengths were obtained in pixels and multiplied by 0.175 to yield millimeters on the detector plane. No magnification correction was applied. H and T were averaged across the two observers, and CTR was calculated from these means. d was calculated for each observer, and the resulting values were averaged. Differences in CTR were multiplied by 100 and expressed in percentage points (hereafter, points).

#### T8-referenced CTR

The conventional CTR measures the internal thoracic diameter at its widest level [1]. In this study, we aimed to measure the internal thoracic diameter at the level of the upper margin of T8 because the apparent level of maximum width shifts craniocaudally with respiration. We refer to this measure as the T8-referenced CTR to distinguish it from the conventional CTR (maximal internal diameter). In this paper, radiographic CTR refers to the T8-referenced CTR.

### 5. Derivation and validation of the corrections

Before any pixel data were read, the 90 participants were randomly allocated to a derivation group of 30, in which the corrections were estimated, and a validation group of 60, in which the corrections were evaluated (the research IDs were listed in order, and the first 30 in a permutation generated with a fixed random seed formed the derivation group).

For each participant j in the derivation group, changes in the transverse cardiac and internal thoracic diameters (expiration minus inspiration) were obtained, and their means were used as corrections:

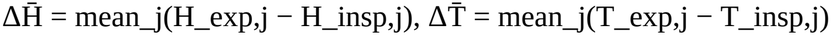

For each participant i in the validation group, expiratory CTR was predicted from the inspiratory image alone (component-wise correction).

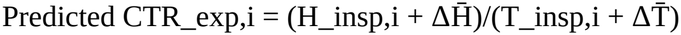

The corrections were not re-estimated in the validation group. For example, with ΔH̅ = +5 mm and ΔT̅ = −10 mm, the predicted expiratory CTR of a participant with H = 130 mm and T = 280 mm at inspiration (CTR 0.464) is (130 + 5)/(280 − 10) = 0.500 (hypothetical values for illustration).

Alongside the component-wise correction, the following predictions were made with the same derivation and validation groups: no correction (the inspiratory CTR used without adjustment); linear regression correction (expiratory CTR = a + b × inspiratory CTR, with a and b obtained by least squares in the derivation group); mean-difference correction (the mean expiratory − inspiratory CTR difference in the derivation group, c, added to the inspiratory CTR); mean prediction (the mean expiratory CTR in the derivation group applied to all participants); and diaphragmatic displacement correction (ΔT̅ in component-wise correction replaced by k × d, where k is the slope of a line through the origin fitted to the change in internal thoracic diameter against d in the derivation group). Because diaphragmatic displacement correction also uses an expiratory image to obtain d, the information available for this method differs from that available for the other correction methods, which predict from the inspiratory image alone. In addition, as an application of the CT corrections, the changes in the transverse cardiac and internal thoracic diameters obtained from CT (true size, Methods 2; the values used were +12.91 mm and −5.14 mm, as fixed in the analysis plan, which differ by 0.01 mm from the values in Results 1 because width was subsequently measured from voxel edge to voxel edge) were converted to lengths on the detector plane using each participant’s magnification M = 1057/(1057 − 57 − z), where z is half the anteroposterior chest diameter in mm, and were used in the component-wise correction formula. M was assumed to be the same during inspiration and expiration.

The respiratory change in each participant’s CTR, ΔCTR = CTR_exp − CTR_insp, was decomposed into the contribution of the change in the transverse cardiac diameter, c_H, and that of the change in the internal thoracic diameter, c_T:

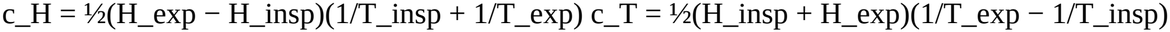

These two terms sum exactly to ΔCTR.

### 6. Outcomes and statistical analysis

For each participant in the validation group, the primary outcome was the amount by which correction brought the predicted expiratory CTR closer to the measured value:

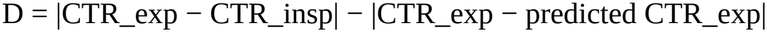

Whether the mean value of D differed from 0 was tested using a paired t-test (equivalent to a one-sample t-test of D; two-sided, significance level 0.05). This was the registered primary question and corresponds to the third aim of the study.

As secondary analyses, the root mean square (RMS) and mean absolute error (MAE) of the residuals (measured − predicted) in the validation group were obtained for each correction method. A CTR of 0.50 or higher was defined as “enlarged,” and the number of participants whose classification differed between inspiration and expiration was determined before correction (measured values at both phases) and after correction (measured inspiratory values and the expiratory values aligned to the inspiratory phase [(H_exp − ΔH̅)/(T_exp − ΔT̅)]). This count is based on the reverse conversion relative to D (which predicts expiration from inspiration). Because the 0.50 threshold was assumed to apply to images taken at inspiration, the count after correction was based on expiratory values aligned to the inspiratory phase. This direction was specified and registered before the measurements were aggregated. To characterize the range of respiratory differences, the 95th percentile of the absolute differences in the validation group was obtained before and after correction, and its interval was estimated from 10,000 resamples with replacement, with the participant as the unit. For the sensitivity analysis, the first participant imaged at each site (three in total) was excluded from both groups, and the estimation of the corrections and the test of the primary outcome were repeated. The three participants were identified from the imaging date and time records before any measurement values were observed. At the site where trial imaging was performed before participant imaging began, the earliest of the 90 participants was selected. As measures of interobserver agreement, we obtained the mean and SD of the differences between the two observers (A − B) in the vertical positions of the T4 point and the diaphragmatic domes, the interobserver SD of d (SD(d_A − d_B)/√2), and the difference between the two images of the same participant in the vertical T4–T8 distance, which does not change with respiration. This last quantity reflects measurement error for vertical lengths and is not necessarily the same as the error in measuring horizontal lengths.

The primary outcome and secondary analyses were evaluated as registered in the analysis plan. In addition, the following analyses were added after the results were seen; no tests were performed for any of them. (1) The differences between the two observers in the transverse cardiac diameter, the internal thoracic diameter, the CTR, and their respiratory changes (mean and mean ± 1.96 SD). (2) Repetition of the analysis from the estimation of the corrections to D, using each observer’s values. (3) A summary of c_H and c_T. (4) An interval from 10,000 repetitions of the procedure from the estimation of the corrections to the mean of D, with the derivation and validation groups each resampled with replacement. Unlike the confidence interval for the primary outcome, this interval includes the uncertainty associated with estimating the corrections in the derivation group. (5) An analysis of the 59 participants remaining after the exclusion of one participant in the validation group whose value was markedly different from those of the others, together with an inspection of that participant’s original images. The inspection was performed by the principal investigator who had not participated in the measurements. The recorded measurement points were superimposed on the images for inspection. The images and points were not saved. (6) A comparison between participants with a negative D and the remaining participants. (7) The vertical deviation of the inner thoracic margin points from the height of the point on the upper margin of the T8 vertebral body (for each observer; 180 images, 360 points), and the difference in this height between the inspiratory and expiratory images of the same participant. The horizontal axis of the image was taken as horizontal.

The sample size was selected to allow the SD of the residuals after correction to be estimated with a relative precision of approximately ±20%. The power for the primary outcome with n = 60 was 0.999 for the effect size obtained from 10 CT patients (standardized difference, 0.67) and 0.66 for the lower limit of its 95% interval (0.31).

The registered analyses were performed with scripts fixed before registration. The analyses added after the results were seen were performed with scripts written afterward. Both used Python 3.13.18 and NumPy 2.5.4. The p values of the t tests were calculated using a function in the scripts. SciPy 1.18.1 was used only in the scripts’ self-tests, to check the results of this function. Figures were generated with Matplotlib 3.11.2. The scripts are publicly available on Zenodo (https://doi.org/10.5281/zenodo.25123837). The measurement data are not publicly available; the conditions for access are given in the Data Availability statement.

#### Use of generative AI

In this study, Anthropic’s Claude (Claude Opus 5, Claude Opus 5.5, Claude Fable 5.1, and Claude Fable 5.2) was used for drafting the text of the registered analysis plan document; writing the code of the analysis scripts, measurement software, and figure-drawing tool; drafting and restructuring the manuscript; and managing records. OpenAI’s GPT-6.2 was used to evaluate the structure of the manuscript. Image measurements were made by the two observers; AI did not generate any measurement values. The AI output was checked as follows. The analysis plan was registered and fixed before the measurements were aggregated. The scripts for the registered analyses were fixed before registration, and the results of the test function included in the scripts were checked against the values of a separate library (SciPy) during self-tests. The scripts and tools were also checked by independent calculations using synthetic data in a Claude conversation separate from the one in which they were written. The numbers in the manuscript were checked mechanically against the analysis output. However, most of these checks were performed using Claude and therefore did not constitute independent human verification. The principal investigator drafted the study protocol. For the analysis plan, the principal investigator decided the primary outcome, the form of correction, and the decision rules; Claude drafted the text of the registered document, which the principal investigator checked and registered. The principal investigator decided on the study design, choice of analyses, criteria for judgment, and acceptance and interpretation of the results. The principal investigator also decided, and instructed, against what criteria and against which primary sources (such as the headers of the original images) the AI output was to be checked. The principal investigator checked the output of the runs of the analysis tools and compared the main numbers (such as the mean D for the primary outcome and the values in the table comparing the correction methods) with the analysis output. The principal investigator personally inspected the original images of one participant whose values differed markedly from those of the others, personally operated the measurement software to check its behavior, read the original papers of the cited literature, checked the figures and tables, and read the entire manuscript. When doubts arose, the principal investigator made the necessary corrections. The principal investigator takes responsibility for the entire manuscript.

### 7. Ethics and registration

This study, including the two radiographic exposures performed for research, was approved by the Research Ethics Committee of the Faculty of Medicine, University of Miyazaki (approval number O-1996, August 28, 2026). Written informed consent was obtained from all the participants. The analysis plan was registered in the OSF Registries after imaging and measurements had been completed and before the measurements were aggregated (November 28, 2026; https://osf.io/84j5k; https://doi.org/10.17605/OSF.IO/84J5K). The rule for selecting component-wise correction as the primary correction method (d is not used if the interobserver SD of d is 8 mm or more) was applied with the value from preliminary measurements (10.29 mm) before the radiographs were received. A list of deviations from the registered content is given in S1 Appendix.

## Results

### 1. CT exploration

In the 10 CT patients, the median expiratory − inspiratory difference in CTR was 6.26 points in true three-dimensional size and 6.01 points in projection (Table 1). On expiration, the transverse cardiac diameter widened (true three-dimensional size: mean +12.91 mm, SD 8.61) and the internal thoracic diameter narrowed (mean −5.15 mm, SD 3.83). In projected values, the change in the transverse cardiac diameter was a mean of +13.12 mm (SD 10.62), and that in the internal thoracic diameter was a mean of −9.45 mm (SD 6.75). When changes in projected values were decomposed into magnified true-size changes and changes attributable to magnification, the change in the transverse cardiac diameter was +13.12 = +16.61 − 3.49 mm, and the change in the internal thoracic diameter was −9.45 = −6.12 − 3.33 mm. On expiration, the between-patient variation in CTR decreased (SD: projected, 6.25 → 3.28; true three-dimensional size, 5.86 → 3.07).

The median bias in CTR due to AP projection (projected − true three-dimensional size) was +3.37 points at inspiration and +3.19 points at expiration. The median difference in this bias between inspiration and expiration was −0.047 points (paired Wilcoxon test, p = 0.375). The median magnification at the inner rib margin was 1.20 at inspiration and 1.18 at expiration, and the depth of the inner rib margin differed between inspiration and expiration by a mean of 10.4 mm (median, 8.6 mm). The ratio k of the change in the internal thoracic diameter to d was 0.171 (r = 0.73) (0.184 with T6 as the reference vertebra and 0.171 with T7).

In the comparison of correction forms (S1 and S2 Tables), the residuals of the multiplicative form (multiplication by a ratio) exceeded those of the additive form (addition of a difference) in all 12 combinations (both in the fit to the 10 patients and in the leave-one-out validation). For the prediction of CTR, the RMS was smallest for linear regression (prediction of expiratory CTR as a linear function of inspiratory CTR). Its slope differed from each of 1 (corresponding to the additive form), 1.135 (corresponding to the multiplicative form), and 0 (corresponding to a constant). This slope reflects differences between individuals and is not the slope of change within an individual. In the form applying the changes in the transverse cardiac and internal thoracic diameters separately, applying the changes in mm yielded a smaller RMS than applying them as proportions. When only the internal thoracic diameter was predicted, the RMS of linear regression was larger than that for the additive form.

### 2. Participant characteristics and measurement reproducibility

For all 90 participants and 180 images, both observers completed the measurements, and no quantity used in the analyses was missing. The participants’ mean age was 53.8 years (SD 12.5), and the sample comprised 46 men and 44 women. Participant characteristics are shown in Table 2. Data on age, sex, and anteroposterior chest diameter were complete. In 2 images, one observer used a vertebra other than T8, and in 2 participants, the reference vertebra differed between the two images.

**Table 2.**
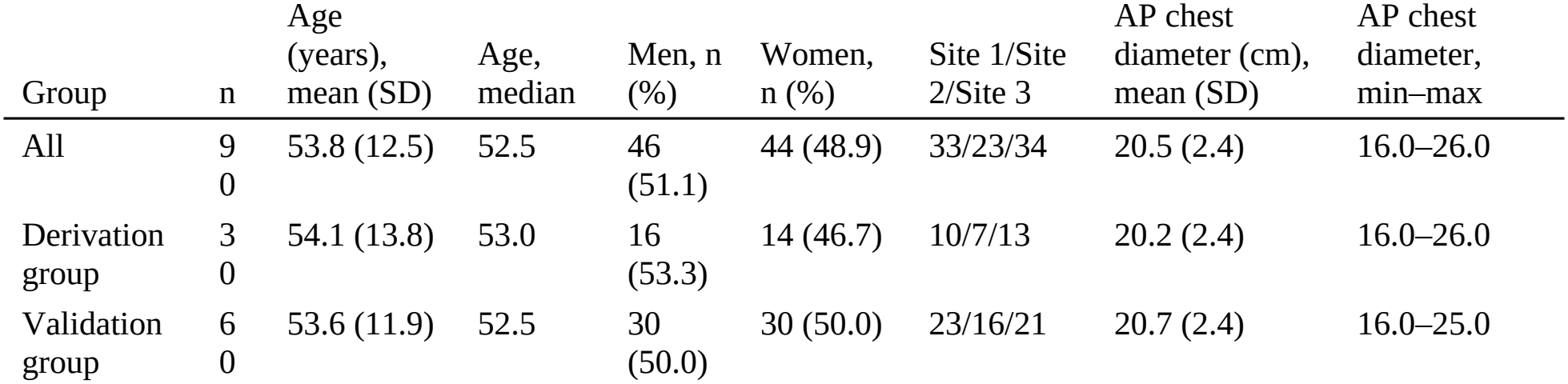
Participant characteristics.

| Group | n | Age (years), mean (SD) | Age, median | Men, n (%) | Women, n (%) | Site 1/Site 2/Site 3 | AP chest diameter (cm), mean (SD) | AP chest diameter, min–max |
|---|---|---|---|---|---|---|---|---|
| All | 90 | 53.8 (12.5) | 52.5 | 46 (51.1) | 44 (48.9) | 33/23/34 | 20.5 (2.4) | 16.0–26.0 |
| Derivation group | 30 | 54.1 (13.8) | 53.0 | 16 (53.3) | 14 (46.7) | 10/7/13 | 20.2 (2.4) | 16.0–26.0 |
| Validation group | 60 | 53.6 (11.9) | 52.5 | 30 (50.0) | 30 (50.0) | 23/16/21 | 20.7 (2.4) | 16.0–25.0 |

Age refers to age at the time of imaging. SD denotes the sample standard deviation.

Interobserver agreement is shown in Table 3. For vertical positions, the SD of the difference between the two observers was 2.86 mm (right) and 4.39 mm (left) at the diaphragmatic domes and 8.82 mm at T4. The interobserver SD of d was 4.73 mm. The SD of the difference in the T4–T8 distance between the two images of the same participant was 3.73 mm (observer A) and 2.43 mm (observer B).

**Table 3.** Interobserver agreement (A − B; lengths in mm on the detector plane, CTR in points).

| Quantity | All: n, mean, SD | Excluding one participant: n, mean, SD |
|---|---|---|
| Vertical position of T4 | 180, −0.20, 8.82 | — |
| Vertical position of the right diaphragmatic dome | 180, −0.11, 2.86 | — |
| Vertical position of the left diaphragmatic dome | 180, +0.29, 4.39 | — |
| Interobserver SD of d | 90, —, 4.73 | — |
| T4–T8, difference between the two images (A/B) | 89, −0.27/−0.21, 3.73/2.43 | — |
| Transverse cardiac diameter H | 180, 0.11, 5.64 | 178, 0.12, 5.67 |
| Internal thoracic diameter T | 180, 1.13, 19.95 | 178, −0.35, 3.91 |
| CTR | 180, −12.63, 170.90 | 178, 0.11, 2.00 |
| ΔH | 90, 1.86, 5.70 | 89, 1.90, 5.72 |
| ΔT | 90, 2.39, 27.63 | 89, −0.50, 3.84 |
| ΔCTR | 90, −24.76, 241.67 | 89, 0.71, 1.98 |

For horizontal measurements, the difference between the two observers in the transverse cardiac diameter had a mean of 0.11 mm and an SD of 5.64 mm (180 images). The differences in the internal thoracic diameter and CTR were strongly influenced by the values of one participant in the validation group. Across all participants, the SD of the difference was 19.95 mm for the internal thoracic diameter and 170.90 points for the CTR; excluding this participant (178 images), these were 3.91 mm and 2.00 points, respectively. For respiratory changes, the difference between the two observers in the change in transverse cardiac diameter (ΔH) had a mean of +1.86 mm and an SD of 5.70 mm (90 participants), with observer A recording greater widening on expiration. The SD of the difference between the two observers in the change in CTR (ΔCTR) was 241.67 points for all participants and 1.98 points after excluding the one participant (89 participants). Because the primary outcome D was derived from the mean of the two observers’ measurements, half this SD (0.99 points) was also reported as an indicative estimate, assuming that the errors of the two observers were independent.

In this participant, the change in internal thoracic diameter (mean of the two observers) was −145.54 mm and observer B’s ΔCTR was 2298.16 points; on observer B’s expiratory image, the distance between the two points for the left and right inner thoracic margins was less than 30 mm. After the results were seen, the principal investigator superimposed both observers’ points on this participant’s expiratory image and found that observer B’s two inner thoracic margin points lay on the inner rib margin on the same side, with no point on the opposite inner margin. In contrast, observer A’s two points were located on the left and right inner margins. Therefore, the internal thoracic diameter on observer B’s expiratory image for this participant does not represent the distance between the left and right inner margins of the thorax. In accordance with the registered analysis rules, this participant was not excluded from the primary outcome or from the comparison of correction methods (the results for the 59 participants are shown alongside). The summary of contributions (Results 3) focuses on the 89 participants remaining after this exclusion.

The ICC(2,1) for vertical positions was 0.80–0.998, but because the position of the body in the image differs between images, the ICC tends to be close to 1 and is reported for reference only (S3 Table). Mean ± 1.96 SD is shown in S3 Table.

As a check added after the results were seen, we examined the height of the inner thoracic margin points. Relative to the specified height, the inner thoracic margin points were located caudally, by a median of 6.4 mm for observer A and 3.2 mm for observer B (median of the absolute deviations, 7.0 mm and 3.4 mm). Of the 180 images, 8 for observer A and 1 for observer B had deviations of more than 20 mm. The median difference in this height between the inspiratory and expiratory images of the same participant was 2.3 mm and 2.0 mm, respectively (S4 Table).

### 3. Respiratory change in the T8-referenced CTR and its components

In the validation group, the mean absolute difference in the T8-referenced CTR between inspiration and expiration was 5.3 points, and the corresponding 95th percentile was 9.71 points. Of the 60 participants, 24 (40%) crossed the 0.50 threshold; 23 of them were below 0.50 at inspiration and at or above 0.50 at expiration.

In the 30 participants in the derivation group, the transverse cardiac diameter widened by a mean of 5.31 mm and the internal thoracic diameter narrowed by a mean of 10.14 mm on expiration. Using each observer’s values, the change in the transverse cardiac diameter was 5.98 mm for observer A and 4.65 mm for observer B, and the change in the internal thoracic diameter was −9.80 mm and −10.49 mm, respectively.

As an analysis added after the results were seen, the change in CTR was decomposed into the contribution of the transverse cardiac diameter, c_H, and that of the internal thoracic diameter, c_T (Table 4, Fig 3). Among the 89 participants remaining after exclusion of the participant described in Results 2, the means were 2.26 points for c_H and 1.71 points for c_T; the contribution of thoracic narrowing was 0.76 times that of cardiac widening. The medians were 2.17 points for c_H and 1.73 points for c_T. The absolute value of c_T exceeded that of c_H in 34 of the 89 participants. In 70 participants, both c_H and c_T were positive (the cardiac diameter widened and the thoracic diameter narrowed), and in 18, c_H was negative and c_T positive (both the cardiac and thoracic diameters narrowed). One participant had a negative c_T, and no participant had negative values for both contributions. Across all 90 participants, the means were 2.30 points for c_H and 2.29 points for c_T (medians 2.21 and 1.74), and the mean and SD of c_T were strongly influenced by this participant.

**Fig 3.**
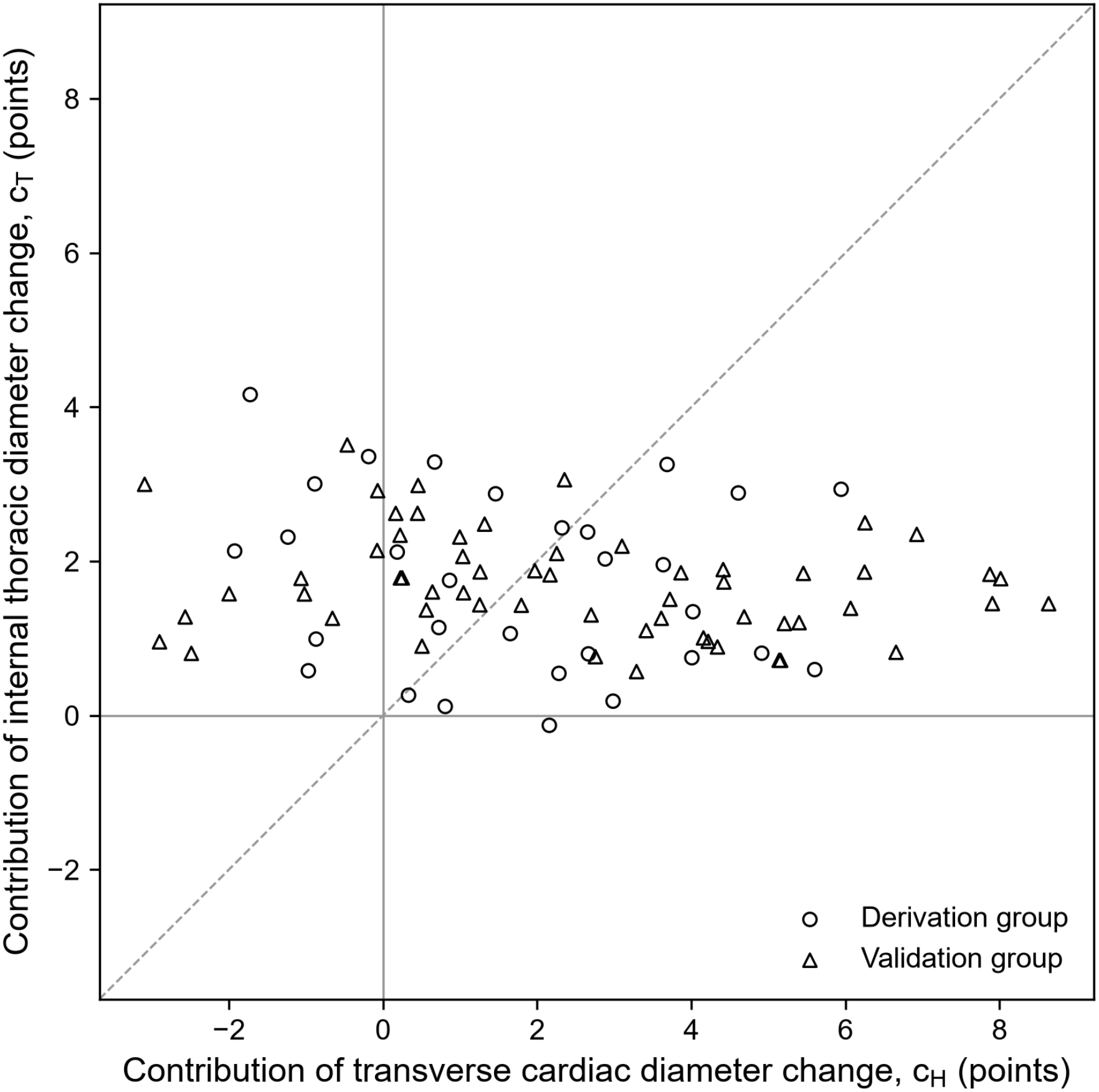
Contributions of the numerator and the denominator. The horizontal axis shows the contribution of the change in the transverse cardiac diameter, c_H, and the vertical axis that of the change in internal thoracic diameter, c_T (points); each participant is shown as one point (○, derivation group; △, validation group). Lines for c_H = 0, c_T = 0, and c_T = c_H are shown. The axis ranges were based on the values of the 89 participants excluding the one participant in the validation group with a measurement protocol deviation. This participant falls outside the displayed ranges and is therefore not shown.

**Table 4.** Decomposition of the respiratory change in CTR (mean of the two observers, points)

| Set | n | c_H, mean (SD), median | c_T, mean (SD), median | \|c_T\| > \|c_H\| | (+,+)/(+,−)/(−,+)/(−,−) |
|---|---|---|---|---|---|
| All (excluding one participant) | 89 | 2.26 (2.75), 2.17 | 1.71 (0.86), 1.73 | 34 | 70/1/18/0 |
| Derivation group | 30 | 1.78 (2.21), 1.91 | 1.73 (1.17), 1.85 | 12 | 22/1/7/0 |
| Validation group (excluding one participant) | 59 | 2.51 (2.97), 2.25 | 1.70 (0.67), 1.60 | 22 | 48/0/11/0 |
| All | 90 | 2.30 (2.75), 2.21 | 2.29 (5.54), 1.74 | 35 | 71/1/18/0 |
| Validation group | 60 | 2.56 (2.97), 2.31 | 2.56 (6.74), 1.67 | 23 | 49/0/11/0 |

### 4. Validation of the correction

When the corrections estimated in the derivation group (transverse cardiac diameter +5.31 mm, internal thoracic diameter −10.14 mm) were applied to the 60 participants in the validation group, the mean absolute difference in CTR between inspiration and expiration decreased by 38%, from 5.306 points before correction to 3.289 points after correction. The mean of D was 2.017 points (SD 2.459; 95% confidence interval, 1.382–2.652), t(59) = 6.355, p = 3.30 × 10⁻⁸ (Fig 4). The value of D was positive in 51 of the 60 participants.

**Fig 4.**
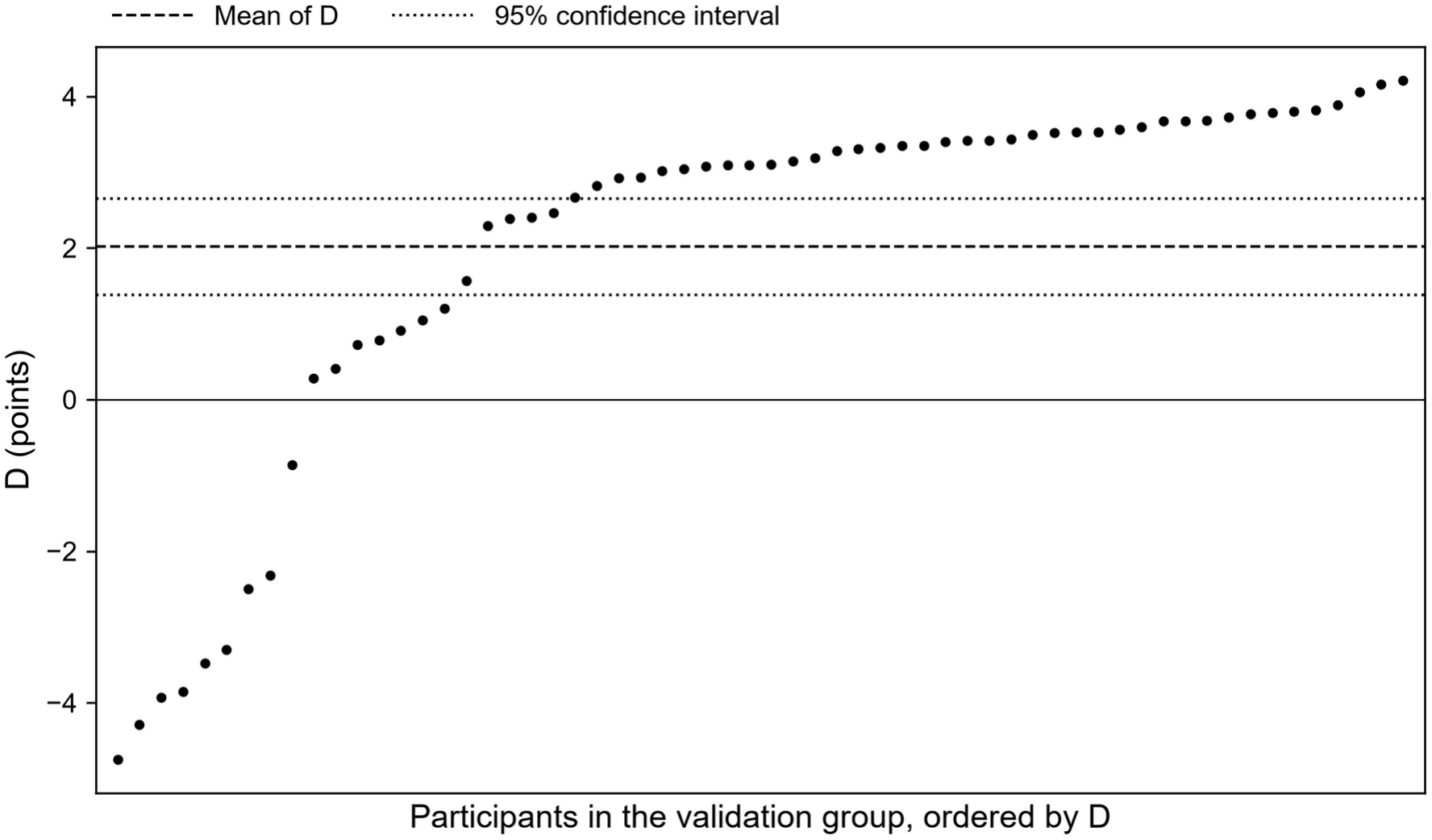
D in the validation group. Each participant is represented by one point. Participants are ordered by D along the horizontal axis. The horizontal lines at 0 (solid), mean D (dashed), and its 95% confidence interval (dotted) are shown. All 60 participants are shown, including one participant in the validation group with a measurement protocol deviation. Participants with a positive D are those in whom the correction brought the prediction closer to the measured expiratory value.

When the analysis was repeated starting with estimation of the corrections using each observer’s values, the mean of D was 2.327 points (95% confidence interval, 1.667–2.987) for observer A, 1.563 points (0.930–2.196) for observer B, and 1.528 points (0.888–2.168) for observer B excluding the one participant. The direction was the same for either observer’s values. The value of D was negative in 9 participants with observer A’s values and in 15 with observer B’s values.

When the procedure, from estimating the corrections to calculating the mean D, was repeated 10,000 times, with the derivation and validation groups each resampled with replacement, the 2.5th–97.5th percentiles of the mean of D were 1.330–2.609 points (median 1.979) and 1.297–2.572 points after excluding one participant. The 2.5th–97.5th percentiles of the corrections were 2.91–7.78 mm for the transverse cardiac diameter and −12.81 to −7.57 mm for the internal thoracic diameter. The direction of the effect remained the same after accounting for uncertainty in estimating the corrections.

### 5. Comparison of correction methods

For all correction methods, the residuals were smaller than those obtained without correction (Table 5). In both the 60- and the 59-participant analyses, the residuals were smallest with linear regression correction. The difference in MAE between linear regression correction and component-wise correction was 0.41 points (60 participants) and 0.41 points (59 participants). In the 59-participant analysis, the difference between RMS and MAE narrowed (for no correction, 9.148 and 5.306 became 5.092 and 4.395).

**Table 5.** Residuals in the validation group (points)

| Correction method | 60 participants: RMS | 60 participants: MAE | 59 participants: RMS | 59 participants: MAE |
|---|---|---|---|---|
| No correction | 9.148 | 5.306 | 5.092 | 4.395 |
| Component-wise correction (primary) | 7.768 | 3.289 | 3.080 | 2.407 |
| Linear regression correction | 7.567 | 2.879 | 2.588 | 1.993 |
| Mean-difference correction | 7.748 | 3.192 | 2.948 | 2.304 |
| Mean prediction | 8.421 | 4.823 | 4.906 | 4.002 |
| Diaphragmatic displacement correction | 7.872 | 3.326 | 3.072 | 2.429 |
| Application of CT corrections | 7.658 | 3.714 | — | — |

The analysis involving 59 participants excluded the participant in the validation group whose value was markedly different from those of the others (Results 2) and was added after the results were seen. The same corrections as in the 60-participant analysis were used.

### 6. Classification at the 0.50 threshold, sensitivity analysis, and participants in whom correction widened the difference

At the 0.50 threshold, the classification differed between inspiration and expiration in 24 of the 60 participants (40%) before correction and in 10 after correction (Table 6). The 95th percentile of the absolute difference was 9.71 points (95% interval, 7.57–12.54) before correction and 5.89 points (5.58–9.09) after correction.

**Table 6.**
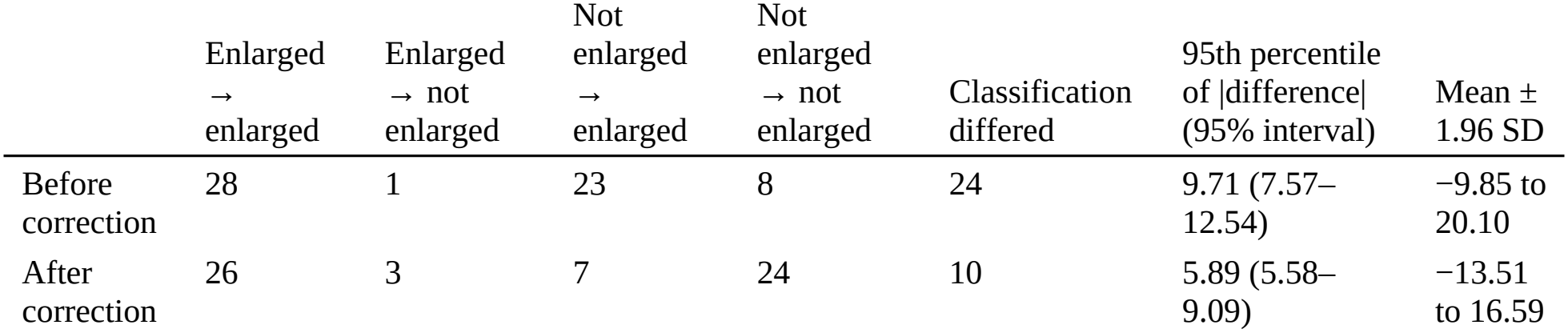
Classification disagreement at the 0.50 threshold and range of respiratory differences (validation group, 60 participants)

|  | Enlarged → enlarged | Enlarged → not enlarged | Not enlarged → enlarged | Not enlarged → not enlarged | Classification differed | 95th percentile of \|difference\| (95% interval) | Mean ± 1.96 SD |
|---|---|---|---|---|---|---|---|
| Before correction | 28 | 1 | 23 | 8 | 24 | 9.71 (7.57–12.54) | −9.85 to 20.10 |
| After correction | 26 | 3 | 7 | 24 | 10 | 5.89 (5.58–9.09) | −13.51 to 16.59 |

Left of each arrow: classification at inspiration; right: classification at expiration (after correction, the expiratory values aligned to the inspiratory phase).

When the first participant imaged at each site (three participants) was excluded, the corrections estimated from the 29 participants in the derivation group were +5.22 mm for the transverse cardiac diameter and −10.33 mm for the internal thoracic diameter. The mean of D in the 58 participants in the validation group was 1.961 points (95% confidence interval, 1.307–2.614), p = 1.42 × 10⁻⁷.

Correction widened the difference (negative D) in 9 of the 60 participants (15%). After the results were seen, these 9 participants were compared with the remaining 51 across five measures (because, by the formula, D is negative when the change in CTR on expiration is less than half of that participant’s predicted change by component-wise correction [predicted expiratory CTR − inspiratory CTR], this is a comparison between groups formed on the basis of the outcome; no tests were performed). The diaphragm also rose on expiration in the 9 participants (d was negative in all 60 participants). In these 9 participants, the transverse cardiac diameter did not widen on expiration (it narrowed in 8), and the internal thoracic diameter narrowed in all 9. In these 9 participants, ΔCTR was near 0 for both observers (−3 to 2 points), and the sign differed between the two observers in 5 of the 9 (1 of the 51). No participant showed a pattern suggesting that the inspiration and expiration images had been reversed. None of the 9 participants was the first participant imaged at a site, and none had different reference vertebrae identified in the two images. The records did not establish why the transverse cardiac diameter failed to widen (S2 Appendix).

## Discussion

### Principal findings

In this study, we quantified respiratory variation in the T8-referenced CTR on supine AP chest radiographs of healthy individuals, examined its components, and evaluated whether this variation could be corrected. Three principal findings emerged. First, the mean absolute difference in CTR between maximal inspiration and quiet expiration was 5.3 points, with a 95th percentile of 9.71 points. Second, both widening of the transverse cardiac diameter and narrowing of the internal thoracic diameter contributed to the variation in CTR. Among the 89 participants remaining after exclusion of one participant (for whom, on one image measured by one observer, the internal thoracic diameter did not represent the distance between the left and right inner margins), the mean contribution of the change in internal thoracic diameter was 0.76 times that of the change in transverse cardiac diameter. Third, compared with treating the inspiratory CTR as the expiratory value without adjustment (no correction), correction using the mean changes in both components reduced the mean absolute prediction error of expiratory CTR by 38% in the internal validation group. The direction of the reduction in prediction error was consistent in the observer-specific analyses, the analysis excluding this participant, and the resampling analysis that accounted for uncertainty in estimating the corrections.

### Contributions of the transverse cardiac and internal thoracic diameters to respiratory variation in the CTR

Respiratory variation in CTR cannot be explained by changes in the size of the cardiac silhouette alone. The first-order approximation of the change in CTR, ΔCTR ≈ ΔH/T − (H/T^2^)·ΔT, shows that the contribution of a change in internal thoracic diameter also depends on the CTR itself. For example, at a CTR of about 0.5, a 10-mm narrowing of the internal thoracic diameter increases the CTR by approximately the same amount as a 5-mm widening of the transverse cardiac diameter. In the decomposition analysis of the 89 participants, the mean contributions of changes in the transverse cardiac and internal thoracic diameters were 2.26 and 1.71 points, respectively; thus the contribution of thoracic narrowing was 0.76 times that of cardiac widening. In the analysis of all 90 participants, the mean contributions of the two components were almost equal (2.30 and 2.29 points); however, this result was strongly influenced by the value of one participant, in whom the internal thoracic diameter did not represent the distance between the left and right inner margins.

Widening of the transverse cardiac diameter on expiration has also been reported in a previous study using inspiratory and expiratory CT [12]. With respiration, the heart moves mainly in the craniocaudal direction, a motion related to that of the diaphragm [15], and the heart changes shape [16]. In the validation group of this study, the diaphragm also rose on expiration in all 60 participants. Changes in the position and shape of the heart with respiration may therefore contribute to changes in the transverse cardiac diameter on the frontal image. Narrowing of the internal thoracic diameter on expiration is consistent with reports of rib rotation and changes in thoracic dimensions as lung volume decreases in the supine position [17]. However, the transverse cardiac diameter narrowed on expiration in 18 of the 90 participants, indicating individual differences in the response to respiration. The decomposition in this study mathematically partitions the measured change in CTR and does not directly test the physiological mechanisms underlying the changes in each component.

### Performance and interpretation of component-wise correction

Component-wise correction estimates the mean changes in the transverse cardiac and internal thoracic diameters separately and predicts the expiratory CTR from the inspiratory image. Unlike the decomposition, which uses each participant’s measured values, this method uses the mean changes in the group and therefore does not estimate participant-specific changes in the transverse cardiac and internal thoracic diameters. However, this method expresses the corrections as physical changes in each diameter (mm).

Among the correction methods compared, linear regression correction yielded the smallest prediction error in both the registered analysis of 60 participants and the post hoc analysis of 59 participants. The difference in mean absolute error (MAE) between linear regression correction and component-wise correction was 0.41 points in both analyses. This difference was smaller than that in MAE between no correction and component-wise correction (2.02 points for 60 participants and 1.99 points for 59 participants). However, no statistical test of the differences between the correction methods was performed, and the results do not show that the two methods performed equivalently. The relative utility of the two methods warrants further investigation in terms of predictive performance and the interpretability of the corrections.

Diaphragmatic displacement correction did not yield a smaller MAE than component-wise correction. This method also uses information from the expiratory image; therefore, the information available for this method differs from that available for the other correction methods, which use only the inspiratory image. The interobserver SD of diaphragmatic displacement was 4.73 mm, about one tenth of the mean displacement (−50.65 mm). The coefficient k, which relates the change in internal thoracic diameter to diaphragmatic displacement, was 0.171 on CT and 0.1690 on radiographs. However, because diaphragmatic displacement was measured differently in the two modalities (as the mean height of the lung base on CT and position of the diaphragmatic dome on radiographs), little can be concluded from the similarity of these values. Measurement errors in diaphragmatic displacement and individual differences in rib motion [17] may have affected the performance of the correction method, but these effects were not examined in this study.

Component-wise correction increased the prediction error in 9 participants (15%). In these participants, the transverse cardiac diameter did not widen on expiration. A correction that adds the same increase in transverse cardiac diameter for every participant cannot adequately account for such individual differences. Therefore, the reduction in prediction error observed in the group as a whole does not indicate that the correction is effective for every participant.

### Role of the CT exploration

The CT analysis was performed to explore the relationship between respiratory changes in morphology and projection effects and to select the form of the correction model. In the 10 CT patients, widening of the transverse cardiac diameter and narrowing of the internal thoracic diameter on expiration were also observed in true three-dimensional sizes, which are not affected by projection magnification. These findings were consistent with the direction of the changes observed on the chest radiographs.

When the projection onto supine AP images was calculated from CT, the changes in the transverse cardiac and internal thoracic diameters reflected changes in both true size and magnification with respiration. In these 10 patients, the median difference between inspiration and expiration in the bias in CTR due to projection was small (−0.05 points, p = 0.38). A nonsignificant result does not show that the bias is the same in the two phases. In our exploratory reading of these 10 patients, this small difference appeared to result from two effects that offset each other: an increase in the bias as the true-size CTR increased on expiration and a decrease in the bias as the ratio of the magnifications of the heart and the inner rib margins became smaller on expiration (the depth of the inner rib margins differed between inspiration and expiration by a mean of 10.4 mm). These findings may not apply under different imaging geometries.

The form of the correction model was determined first in the CT exploration and was not changed after the radiographic values were examined. In the CT exploration, the residuals obtained with additive correction were smaller than those obtained with multiplicative correction, and the prediction error for the CTR was smallest with linear regression correction. Linear regression correction also yielded the smallest prediction error on chest radiographs, and when the changes in the transverse cardiac and internal thoracic diameters obtained from CT were converted to lengths on the detector plane and applied, the prediction error was also smaller than that obtained without correction (MAE 3.714 vs. 5.306 points).

However, the CT patients had COPD and differed from the healthy individuals in the radiographic study with respect to population, breathing conditions, imaging geometry (the CT calculation used an SID of 1000 mm and 20 mm from the back to the image plane, whereas this study used an SID of 1057 mm and 57 mm from the tabletop to the detector plane), and the reference used for length measurement. Because the participants in the radiographic study did not undergo CT, the observed changes in CTR cannot be directly decomposed into anatomical changes and projection effects.

### Clinical implications and future research

These findings provide a reference for serial comparison of supine AP chest radiographs obtained from the same patient. When 60 healthy individuals were imaged on the same occasion at maximal inspiration and quiet expiration, the 95th percentile of the absolute difference in the T8-referenced CTR was 9.71 points (95% interval, 7.57–12.54). This result shows that even without any change in disease status over time, respiratory phase differences can produce CTR differences of this magnitude. However, this value represents the difference between the two fixed phases, maximal inspiration and quiet expiration, and is toward the larger end of the differences expected between two routine examinations.

Moreover, this value was obtained under specific imaging and breathing conditions and is not a reference value for assessing changes in CTR over time in patients. Classification disagreement at the 0.50 threshold decreased from 24 to 10 participants when the expiratory values were corrected to the inspiratory phase. However, this result concerns the stability of classification at a threshold used for convenience and does not indicate diagnostic accuracy for cardiomegaly.

The correction model in this study is intended for conversion between two specific phases, maximal inspiration and quiet expiration. Because the degree of inspiration is not known for images taken in clinical practice, this correction cannot be applied to them without modification. Future studies should examine correction methods that incorporate image-derived indicators of the degree of inspiration, such as diaphragmatic position, and should externally validate these methods in patient populations and under different imaging conditions.

### Strengths and limitations

The strengths of this study include imaging the same participants on the same occasion at different respiratory phases, decomposing the change in CTR into the contributions of the transverse cardiac and internal thoracic diameters, obtaining independent measurements from two observers, and evaluating predictive performance in participants other than those used to derive the corrections.

This study also has several limitations.

First, unlike the conventional CTR, this study aimed to measure the internal thoracic diameter at the level of the upper margin of the T8 vertebral body. We did not compare this measure with conventional CTR using the maximal internal thoracic diameter. Therefore, existing knowledge about CTR and the clinical validity of the 0.50 threshold cannot be directly applied to the T8-referenced CTR used in this study.

Second, interobserver variation and a problem in the measurement procedure were observed in the image measurements. In one participant, the internal thoracic diameter measured by one observer on one image did not represent the distance between the left and right inner margins. This participant was included in the primary analysis in accordance with the registered analysis plan, and the reduction in prediction error was also observed in the post hoc analysis excluding this participant. In addition, the SD of the interobserver difference in the respiratory change in transverse cardiac diameter (5.7 mm) was comparable to the correction (5.31 mm), and the observer-specific corrections (5.98 and 4.65 mm) and the means of D (2.33 and 1.56 points) also differed. After excluding this participant, the SD of the interobserver difference in the change in CTR was 1.98 points. Assuming that the measurement errors of the two observers were independent, the estimated SD of the error in the mean of the two observers is 0.99 points; however, the validity of this assumption has not been confirmed. Both values were smaller than the mean of D (2.017 points). Furthermore, observer A’s inner thoracic margin points were located caudally to the specified height, with a median of 6.4 mm. The difference in this position between the inspiratory and expiratory images of the same participant was relatively small (median 2.3 mm), but the effect of this displacement on CTR and on the performance of the correction was not quantified.

Third, the study population and imaging conditions were limited. The participants were healthy volunteers from the staff of three sites, and the sample did not include patients. The correction model was validated internally within the same study population. Furthermore, the corrections were estimated as lengths on the detector plane in a specific imaging geometry (SID 1057 mm, 57 mm from the tabletop to the detector plane, CR) and cannot be applied directly to different imaging conditions, such as portable radiography in the ward. Imaging was limited to two respiratory phases, and no records were available for retrospective verification of whether the instructed respiratory positions were maintained during exposure. A previous study reported that the positions of the diaphragm and heart change even during breath-holding in the supine position [21], and such variation was also not addressed by the correction used in this study.

Fourth, the CT exploration had technical limitations. It was limited to 10 patients with COPD, and the projection calculations used only a single imaging geometry. The cardiac region was defined by cutting at 20 mm caudal to the tracheal bifurcation. The software version and resolution setting used for automatic segmentation were not recorded, and the segmentation of the vertebrae and ribs was not visually assessed for mislabeling in all cases. Such mislabeling has been reported as a typical failure of the software used [20].

Finally, the anteroposterior chest diameter was measured with a tape measure in whole centimeters, and changes with posture were not considered. The results of preliminary measurements were used to select the primary correction method. The analysis plan was registered after imaging and measurement had been completed but before the measurement values were aggregated.

## Conclusions

Respiratory variation in the T8-referenced CTR on supine AP chest radiographs of healthy individuals resulted from both widening of the transverse cardiac diameter and narrowing of the internal thoracic diameter. Correction using the mean changes in both components reduced the prediction error for expiratory CTR in the internal validation group.

## Data Availability

The measurement data underlying this study cannot be shared publicly because the participants did not consent to public data sharing and because the participants, a small group of staff members at three sites, could potentially be identified by combining their attributes. The data are available on reasonable request from the Research Ethics Committee of the Faculty of Medicine, University of Miyazaki, for researchers who meet the criteria for access to confidential data, subject to approval by the ethics committee and to the conditions of the participants’ consent. The analysis scripts are publicly available on Zenodo (https://doi.org/10.5281/zenodo.25123837).

## Acknowledgments

We would like to thank Editage (www.editage.jp) for English language editing.

## Notes

### Competing Interest Statement

The authors have declared no competing interest.

### Author Declarations

This study, including the two radiographic exposures performed for research, was approved by the Research Ethics Committee of the Faculty of Medicine, University of Miyazaki (approval number O-1996, August 28, 2026).

### Funding

- Ministry of Education, Culture, Sports, Science and Technology: 26259804

