## Supplementary material for "Respiratory variation in the T8-referenced cardiothoracic ratio on supine anteroposterior chest radiographs: Quantification, component decomposition, and correction in healthy volunteers": S1 Appendix

**S1 Appendix. List of deviations from the registered analysis plan.**

**Part A. Differences from the original study plan that occurred before registration (as recorded in Section 9 of the registered analysis plan)**

| # | Original plan | Actual | Reason recorded in the registration |
| --- | --- | --- | --- |
| 1 | 94 participants (30 + 64) anticipated | 90 participants (30 + 60) | The number of participants imaged was 90; the number communicated by one site differed |
| 2 | The primary correction method was to be chosen from the interobserver SD of d in the 30 participants of the derivation group (component-wise correction if the SD was 8 mm or more) | Component-wise correction was chosen as primary using the SD of 10.29 mm in preliminary measurements (different radiographs, 7 pairs), before the analysis team received the radiographs of this study. The SD in the main measurements (4.73 mm) did not change the primary method | No record stating the reason was found. Deciding the rule with the preliminary value had been planned before the decision |
| 3 | Deviations from the instructed respiratory position were to be recorded with a checklist | Not used | According to the principal investigator’s explanation, no one could judge whether a participant had inhaled sufficiently or was at the end of quiet expiration, so having it judged was not meaningful, and the procedure would become cumbersome and could not be carried out. No record of when it was decided not to use the checklist was found. Cases that deviated from the respiratory position cannot be identified afterwards |
| 4 | One person other than the 90 participants was to be imaged at four respiratory positions | Not performed | In accordance with the prespecified condition (not performed if the interobserver SD of d in the preliminary measurements was 5 mm or more) |
| 5 | The anteroposterior chest diameter was to be measured with a caliper | Measured with a tape measure, in whole centimeters | Practical constraints at the sites |
| 6 | External registration of the analysis plan | Registered after imaging was completed and both observers had reported that measurement was complete, and before any measurement was aggregated | The need for registration was recognized after imaging |
| 7 | — | The research IDs of two participants in the table of anteroposterior chest diameters were corrected; at one site, the diameters were written by hand at imaging and entered into the table afterwards | Transcription errors |
| 8 | Diaphragm polylines were to be placed from the medial to the lateral end | One observer placed the right diaphragm polyline from the lateral to the medial end in the first half of measurement (reported by the observer before any measurement was aggregated); no re-measurement. Counted afterwards from the tool records (of 180 images and 90 participants per observer): right diaphragm polyline placed from the lateral end, observer B 142 images (71 participants) and observer A 4 images (3 participants); left diaphragm polyline placed from the lateral end, observer B 1 image (1 participant) and observer A 5 images (4 participants) | The measurement tool aligns the direction of the polyline; the quantities used in the analysis do not depend on the order of the points (checked with synthetic data) |
| 9 | Order of imaging in the recruitment notice: expiration first, then inspiration | Maximal inspiration first, then quiet expiration, in all 90 participants | If the irradiation field is set at maximal inspiration, the lungs at quiet expiration fall within it, and both images can be taken without moving the image receptor |

**Part B. Analyses added after the results were seen (not prespecified; no tests were performed)**

| # | Analysis | Where reported |
| --- | --- | --- |
| 1 | Differences between the two observers in the transverse cardiac diameter, the internal thoracic diameter, the CTR, and their respiratory changes (mean and mean ± 1.96 SD) | Results 2, Table 3, S3 Table |
| 2 | Repetition of the analysis from the estimation of the corrections to D, using each observer’s values | Results 4 |
| 3 | Summary of the contributions c_H and c_T | Results 3, Table 4, Fig 3 |
| 4 | Interval from 10,000 repetitions of the procedure from the estimation of the corrections to the mean of D, with both groups resampled | Results 4 |
| 5 | Analysis of the 59 participants remaining after exclusion of one participant whose value was markedly different from those of the others, and inspection of that participant’s original images by the principal investigator | Results 2, Results 5, Table 5 |
| 6 | Comparison between the 9 participants with negative D and the remaining 51 participants | Results 6, S2 Appendix |
| 7 | Vertical deviation of the inner thoracic margin points from the height of the upper margin of the T8 vertebral body | Results 2, S4 Table |

The registered primary outcome and secondary analyses were performed as registered. The analyses in Part B were reported alongside them and did not change the registered results.
