## Supplementary material for "Respiratory variation in the T8-referenced cardiothoracic ratio on supine anteroposterior chest radiographs: Quantification, component decomposition, and correction in healthy volunteers": S1 Table

**S1 Table. Leave-one-out RMS (points) of the forms predicting the CTR in the 10 CT patients, and the slope of the linear regression.**

| Form | Projected | True 3D size |
| --- | --- | --- |
| Mean expiratory value applied to everyone (constant) | 3.453 | 3.240 |
| Additive | 4.254 | 4.049 |
| Multiplicative (ratio of means) | 5.091 | 4.909 |
| Multiplicative (least squares) | 4.936 | 4.766 |
| Linear regression | 2.257 | 2.178 |
| Component-wise (mm) | 4.446 | 4.106 |
| Component-wise (proportion) | 5.075 | 4.900 |

For the projected CTR, the slope of the linear regression was 0.4288 (95% interval, 0.1827–0.6750), and r² was 0.6686. t tests of the slope (8 degrees of freedom, two-sided): p = 0.0007 against 1 (corresponding to the additive form), p = 0.0002 against 1.135 (corresponding to the multiplicative form), and p = 0.0039 against 0 (corresponding to a constant).
