## Supplementary material for "Respiratory variation in the T8-referenced cardiothoracic ratio on supine anteroposterior chest radiographs: Quantification, component decomposition, and correction in healthy volunteers": S2 Appendix

**S2 Appendix. Comparison between the 9 participants with negative D and the remaining 51 participants in the validation group (analysis added after the results were seen; groups formed on the basis of the outcome; no tests were performed).**

Lengths are in mm on the detector plane; D and CTR are in points. All changes are expiration − inspiration. Values are median and range unless stated otherwise.

| Measure | D < 0 (n = 9) | D ≥ 0 (n = 51) |
| --- | --- | --- |
| D (points) | −3.48 (−4.75 to −0.86) | 3.30 (0.28 to 4.21) |
| Diaphragmatic displacement d, mean of the two observers | −44.91 (−76.45 to −21.68); negative in 9 | −51.05 (−83.45 to −22.46); negative in 51 |
| d, observer A / observer B (median; number negative) | −46.21 (9) / −43.62 (9) | −50.62 (51) / −50.48 (51) |
| Change in transverse cardiac diameter | −5.40 (−9.60 to 1.50); negative 8, positive 1 | 9.92 (−1.45 to 24.96); negative 3, positive 48 |
| Change in internal thoracic diameter | −5.63 (−17.38 to −3.32); negative 9 | −9.56 (−145.54 to −3.00); negative 51 |
| ΔCTR, observer A | −0.30 (−2.96 to 1.94); negative 5, positive 4 | 5.20 (−0.86 to 11.03); negative 1, positive 50 |
| ΔCTR, observer B | 0.34 (−3.06 to 1.78); negative 4, positive 5 | 4.46 (0.92 to 2298.16); positive 51 |
| Sign of ΔCTR the same / different between the two observers | 4 / 5 | 50 / 1 |
| Pattern suggesting reversal of the inspiratory and expiratory images (all three directions reversed) | 0 | 0 |
| First participant imaged at a site / different reference vertebrae in the two images / image with a reference vertebra other than T8 | 0 / 0 / 0 | 2 / 2 / 2 |
| Right diaphragm polyline placed from the lateral end, observer A / observer B (number of participants) | 0 / 7 | 2 / 41 |

The D ≥ 0 group includes the one participant with a measurement protocol deviation (internal thoracic diameter on one expiratory image measured by observer B; Results 2); the extreme values −145.54 mm and 2298.16 points are from this participant. The records did not establish why the transverse cardiac diameter failed to widen in the 9 participants.
