## Supplementary material for "Respiratory variation in the T8-referenced cardiothoracic ratio on supine anteroposterior chest radiographs: Quantification, component decomposition, and correction in healthy volunteers": S2 Table

**S2 Table. Leave-one-out RMS (mm) of the forms predicting the transverse cardiac and internal thoracic diameters in the 10 CT patients.**

Values in parentheses are the residual standard deviations for the fit to the 10 patients (the square root of the sum of squared residuals divided by the number of patients minus the number of estimated coefficients). The forms predicting the CTR are shown in S1 Table.

| Predicted quantity | Value | Constant | Additive | Multiplicative (ratio of means) | Multiplicative (least squares) | Linear regression |
| --- | --- | --- | --- | --- | --- | --- |
| Transverse cardiac diameter | Projected | 18.102 (17.173) | 11.198 (10.623) | 12.556 (11.912) | 12.336 (11.726) | 9.997 (9.298) |
| Internal thoracic diameter | Projected | 34.004 (32.259) | 7.111 (6.746) | 7.731 (7.334) | 7.636 (7.284) | 8.591 (5.821) |
| Transverse cardiac diameter | True 3D size | 12.549 (11.905) | 9.071 (8.606) | 10.773 (10.221) | 10.496 (9.978) | 7.048 (6.350) |
| Internal thoracic diameter | True 3D size | 24.231 (22.987) | 4.037 (3.830) | 4.321 (4.099) | 4.273 (4.079) | 5.151 (3.381) |

Constant = the mean expiratory value applied to everyone.
