## Supplementary material for "Respiratory variation in the T8-referenced cardiothoracic ratio on supine anteroposterior chest radiographs: Quantification, component decomposition, and correction in healthy volunteers": S3 Table

**S3 Table. Interobserver agreement: ICC(2,1) for vertical positions and mean ± 1.96 SD of the differences between the two observers (A − B).**

Lengths are in mm on the detector plane; CTR is in points.

**A. Vertical positions (180 images)**

| Quantity | ICC(2,1) | Mean difference | SD |
| --- | --- | --- | --- |
| Vertical position of T4 | 0.8016 | −0.20 | 8.82 |
| Vertical position of the right diaphragmatic dome | 0.9975 | −0.11 | 2.86 |
| Vertical position of the left diaphragmatic dome | 0.9935 | +0.29 | 4.39 |

Because the position of the body in the image differs between images, the ICC for vertical positions tends to be close to 1 and is given for reference only.

**B. Horizontal measurements and their respiratory changes (analysis added after the results were seen)**

| Quantity | All: n | Mean | SD | Mean ± 1.96 SD | Excluding one participant: n | Mean | SD | Mean ± 1.96 SD |
| --- | --- | --- | --- | --- | --- | --- | --- | --- |
| Transverse cardiac diameter H (per image) | 180 | 0.11 | 5.64 | −10.95 to 11.17 | 178 | 0.12 | 5.67 | −10.99 to 11.24 |
| Internal thoracic diameter T (per image) | 180 | 1.13 | 19.95 | −37.98 to 40.23 | 178 | −0.35 | 3.91 | −8.01 to 7.30 |
| CTR (per image) | 180 | −12.63 | 170.90 | −347.59 to 322.33 | 178 | 0.11 | 2.00 | −3.80 to 4.02 |
| ΔH (per participant) | 90 | 1.86 | 5.70 | −9.32 to 13.03 | 89 | 1.90 | 5.72 | −9.30 to 13.11 |
| ΔT (per participant) | 90 | 2.39 | 27.63 | −51.76 to 56.54 | 89 | −0.50 | 3.84 | −8.03 to 7.03 |
| ΔCTR (per participant) | 90 | −24.76 | 241.67 | −498.44 to 448.92 | 89 | 0.71 | 1.98 | −3.18 to 4.60 |

“Excluding one participant” excludes the participant in the validation group with a measurement protocol deviation (Results 2).
