## Supplementary material for "Respiratory variation in the T8-referenced cardiothoracic ratio on supine anteroposterior chest radiographs: Quantification, component decomposition, and correction in healthy volunteers": S4 Table

**S4 Table. Height of the inner thoracic margin points (detector plane, mm; a check added after the results were seen).**

dy = vertical coordinate of the inner thoracic margin point − vertical coordinate of the point on the upper margin of the T8 vertebral body. Positive values are caudal.

| Quantity | Observer A | Observer B |
| --- | --- | --- |
| Median dy | 6.39 | 3.15 |
| Median \|dy\| | 6.96 | 3.42 |
| 90th percentile of \|dy\| | 14.52 | 7.76 |
| Maximum \|dy\| | 27.30 | 93.79 |
| Points caudal/cranial / at 0 (of 360 points) | 313 / 44 / 3 | 294 / 64 / 2 |
| Images deviating by more than 5 mm (of 180; inspiration/expiration) | 165 (85 / 80) | 91 (34 / 57) |
| Images deviating by more than 10 mm | 89 (40 / 49) | 13 (1 / 12) |
| Images deviating by more than 20 mm | 8 (3 / 5) | 1 (0 / 1) |
| Absolute difference in height between the two images of the same participant: median | 2.31 | 1.99 |
| Same: maximum | 22.63 | 88.27 |
| Same: participants exceeding 5 mm / 10 mm (of 90) | 18 / 1 | 10 / 1 |

Difference between the two observers (mean of the right and left dy for each image, A − B; 180 images): mean 2.70, SD 7.32.

Note: The horizontal axis of the image was taken as horizontal. In 2 images, the lower vertebral landmark placed by one of the observers was not on T8; in those images, the upper margin of the designated vertebra was used as the reference. The deviation for each image was defined as the larger of the right and left values.
